# Environmental surveillance reveals microbial contamination of community water sources following flooding in south-western Uganda

**DOI:** 10.64898/2026.12.30.26371742

**Authors:** Andrew Nsawotebba, Catherine Tusingwire, Valeria Nakintu, Jonathan Kabazzi, Innocent Morunyanga, Vallence Uragiwenimana, Joy Ebonwu, Grace Najjuka, Herbert Nabaasa, Susan Nabadda

## Abstract

Floods disrupt water, sanitation, and hygiene services, exposing communities to fecally contaminated water. Clinical surveillance detects waterborne disease only after people become ill and seek care, while environmental surveillance measures hazards directly. However, few flood-emergency deployments of environmental surveillance in sub-Saharan Africa have been described. After severe flooding in Kisoro District, southwestern Uganda, the Ministry of Health assessed flood-affected community water sources from 29 March to 1 April 2026. We purposively collected 15 samples from five locations: reservoirs, a protected spring, public tap stands, floodwater pools, and stagnant surface water used for domestic purposes. We concentrated samples using magnetic hydrogel particles and tested them with commercial real-time polymerase chain reaction assays for enteric, respiratory, zoonotic, and viral hemorrhagic fever targets. All 15 samples were cultured by membrane filtration. At least one enteric virus was detected in 8 of 15 samples (53.3%; 95% confidence interval 26.6 to 78.7). Enteric adenovirus, a human-specific fecal marker, was found at four of the five locations, including both samples from a reservoir used for untreated domestic purposes and stagnant water collected by households. Every floodwater pool contained an enteric virus, while all three tap stands and the protected spring tested negative. Fourteen samples grew Gram-negative bacteria, most often *Klebsiella* and *Aeromonas species*. *Escherichia coli*, the only fecal-specific bacterial indicator, was found in just one floodwater pool. All viral signals were near the limit of detection. No recovery control was processed, and the assays were not validated for environmental water; therefore, the findings indicate contamination but do not quantify it. Environmental surveillance conducted within days of the flood, using existing national laboratory and environmental assessment capacity, identified water sources used by the community and school that showed human fecal contamination, as well as damaged structures that plausibly explain it.

## Introduction

Floods are among the most frequent climate-related disasters, accounting for a large share of recorded natural disasters that affect millions of people each year [1]. Climate change is increasing the frequency and intensity of extreme rainfall, and the resulting flash floods and prolonged inundation fall most heavily on low- and middle-income countries, where infrastructure and health systems are least prepared to absorb them [1,2]. Beyond immediate deaths and damage, floods mobilize sewage, livestock waste and contaminated sediment into water that communities use, raising the risk of waterborne and environmentally transmitted disease [3,4].

Flood-related disruption of water, sanitation and hygiene (WASH) services has been associated with diarrheal disease, viral gastroenteritis, hepatitis A and E, leptospirosis, cholera and typhoid fever [4,5]. Pit latrines overflow, drainage fails, and surface runoff carries fecal material into springs, reservoirs, boreholes and piped supplies [6]. In rural sub-Saharan Africa, where many households rely on untreated surface water and communal water points, these changes can quickly increase exposure to enteric pathogens.

Routine disease surveillance relies on people who become ill, seek care, and are diagnosed and reported [7]. This approach is essential, but it is reactive: transmission must already have occurred before cases are recognized. Delays in care-seeking, limited diagnostic capacity, and under-reporting further reduce timeliness, particularly when a disaster disrupts health services. Wastewater and environmental surveillance (WES) complements clinical surveillance by detecting pathogens and their genetic material in environmental samples, independent of health-care use [7]. Built on decades of environmental surveillance for poliovirus and expanded greatly during the COVID-19 pandemic, WES is now used to monitor enteric and respiratory viruses, antimicrobial resistance and emerging pathogens [8,9]. In many studies, WES signals have preceded or tracked trends in reported cases [9], and sentinel WES has informed public health decisions in African settings [10]. Where sewerage coverage is low, as in most of rural Uganda, WHO guidance recognizes sampling of open drains, surface waters and other environmental matrices as part of WES [7].

Floods are a setting where environmental sampling may add particular value, because the main hazard, contaminated water, can be measured directly while clinical data are still sparse [4,5]. Rapid microbiological assessment of flood-affected water can identify contaminated sources and guide targeted actions such as closing or chlorinating water points, providing alternative water, communicating risk, and intensifying surveillance. However, published descriptions of WES deployment during flood emergencies in Africa remain scarce.

Kisoro District in south-western Uganda has steep highland terrain and is repeatedly affected by floods and landslides [11,12]. Floods in January 2022 killed nine people in the district [12,13], and flash floods in February 2026 killed two children, damaged crops, roads and bridges, and affected approximately 200 households [14]. The national seasonal outlook for March–May 2026 listed Kisoro among districts at risk of flooding and warned of increased risk of cholera, typhoid and dysentery [11]. Following heavy rain in March 2026, district and national teams reported flooded sanitation facilities, contaminated water points, livestock access to reservoirs, and continued use of untreated water by communities and schools across several sub-counties.

In response, the Ministry of Health, through the National Health Laboratory and Diagnostic Services and the Department of Environmental Health, deployed a multidisciplinary team to assess microbial contamination of community water sources. The objectives of this investigation were to (i) detect priority viral and bacterial targets in flood-affected water sources, (ii) describe their distribution by water-source type, and (iii) integrate laboratory and field findings to identify settings where public health action was most needed.

## Materials and methods

### Study design

We conducted a cross-sectional environmental surveillance investigation between 29 March and 1 April 2026, in the week following the March 2026 flooding. Flooding of homes, school compounds, and sanitation facilities in the affected sub-counties was reported by 22–23 March 2026 [15]. The design followed a One Health approach, integrating environmental observation, laboratory testing, and public health risk assessment [16].

### Study setting

Kisoro District lies in the highlands of south-western Uganda and borders Rwanda to the south and the Democratic Republic of the Congo to the west. Steep volcanic terrain, high annual rainfall, settlement in valley bottoms, and limited drainage make the district prone to flash floods, landslides, and erosion [11–14]. Heavy rainfall in March 2026 flooded homes, school compounds, water points, and sanitation facilities in several communities. This investigation covered five locations: Jinya Water Source, Chibumba Primary School, Chibumba Trading Center, Uganda Martyrs Sooko Secondary School, and Maziba Water Source (Fig 1). The Ministry of Health, through the National Health Laboratory and Diagnostic Services (NHLDS) and the Central Emergency Response and Surveillance Laboratory (CERSL), led the investigation alongside the Department of Environmental Health.

**Fig 1.**
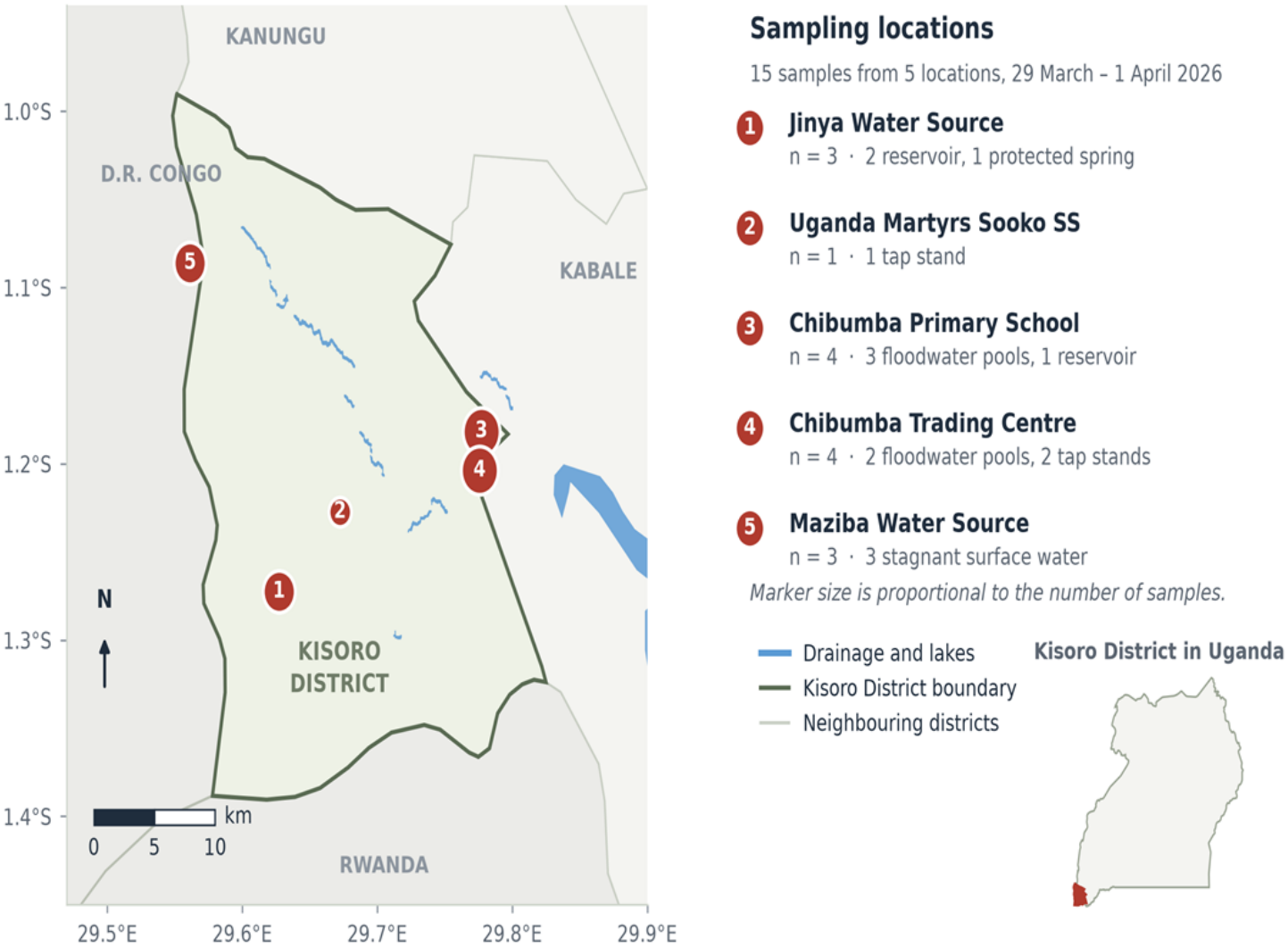
The five sampling locations in Kisoro District, south-western Uganda. Numbered markers show the five locations from which the 15 water samples were collected between 29 March and 1 April 2026; marker size is proportional to the number of samples, and the panel on the right shows the water-source types sampled at each location. Markers are placed at the named water sources and schools. The inset locates Kisoro District within Uganda. National and district boundaries, lakes and drainage are drawn from Natural Earth 1:10 m vector data (public domain; naturalearthdata.com). All layers and marker coordinates are in the World Geodetic System 1984 geographic coordinate reference system (WGS 84, EPSG:4326).

### Data Collection

At each sampling location, environmental health officers used a standardized Environmental Health Rapid Needs Assessment (EH-RNA) form, also known as the post-flood environmental health assessment checklist (S1 Appendix), to document flood impacts, sanitation conditions, infrastructure damage, and human and animal exposure pathways. They completed the identification, flood-impact, water-source, sanitation, hygiene, exposure-pathway, sample collection time, and infrastructure-damage sections at every location. The primary contamination pathway at each location was recorded and is reported in Table 1. The remaining risk-assessment fields—the immediate risk rating, recommended immediate actions, actions already taken, and any referral to the district WASH or surveillance team—were left blank during deployment; therefore, no data are reported here. Transport conditions and receipt times were recorded from laboratory dispatch and receipt records.

**Table 1.** Sampling locations, samples collected, and field observations.

| **Location** | **Samples (n) and type** | **Field observations** | **Main contamination pathway** |
|---|---|---|---|
| Jinya Water Source | 3: reservoir (2), protected spring (1) | High turbidity; flooded diversion channel; unsecured inspection chambers; direct abstraction of untreated reservoir water | Animal access; runoff intrusion |
| Uganda Martyrs Sooko SS | 1: tap stand | Flood-prone school; rainwater harvesting; severe gully erosion next to the school | Environmental exposure of supply |
| Chibumba Primary School | 4: floodwater pools (3), reservoir (1) | Flooded compound; poor drainage; no functional hand-washing facilities | Flooded sanitation |
| Chibumba Trading Center | 4: floodwater pools (2), tap stand (2) | Submerged homes and pit latrines; persistent floodwater pools in communal areas | Sewage contamination |
| Maziba Water Source | 3: stagnant surface water | High turbidity; unrestricted livestock access; community collecting water for domestic use | Surface runoff; fecal contamination |

**Table 2.** Detection frequency by target (samples positive / samples tested) with exact 95% confidence intervals.

| **Method** | **Target** | **Positive / tested** | **% (95% CI)** | **Cq range or CFU/100 mL range** | **Water-source types** |
|---|---|---|---|---|---|
| PCR | Enteric adenovirus | 5/15 | 33.3 (11.8–61.6) | Cq 31.45–35.43 | Reservoir, floodwater, stagnant |
| PCR | Enterovirus | 2/15 | 13.3 (1.7–40.5) | Cq 30.72–34.35 | Floodwater |
| PCR | Rotavirus A | 2/15 | 13.3 (1.7–40.5) | Cq 35.23–36.21 | Floodwater |
| PCR | Any enteric virus | 8/15 | 53.3 (26.6–78.7) | Cq 30.72–36.21 | — |
| PCR | Each of 10 other targets<sup>a</sup> | 0/15 | 0.0 (0.0–21.8) | — | — |
| Culture | *Klebsiella* spp. | 8/15 | 53.3 (26.6–78.7) | 84 – 266 | Reservoir, floodwater, tap stand |
| Culture | *Aeromonas* spp. | 7/15 | 46.7 (21.3–73.4) | 43 – 314 | Floodwater, stagnant |
| Culture | *Raoultella ornithinolytica* | 3/15 | 20.0 (4.3–48.1) | 115 – 207 | Stagnant |
| Culture | *Acinetobacter* spp. | 2/15 | 13.3 (1.7–40.5) | 65 – 87 | Tap stand |
| Culture | *Citrobacter freundii* | 1/15 | 6.7 (0.2–31.9) | 109 | Reservoir |
| Culture | *Escherichia coli* | 1/15 | 6.7 (0.2–31.9) | 77 | Floodwater |
| Culture | *Pseudomonas putida* | 1/15 | 6.7 (0.2–31.9) | 239 | Reservoir |
| Culture | Any Enterobacterales | 12/15 | 80.0 (51.9–95.7) | 77 – 266 | All cultured types |

<sup>a</sup>Rotavirus B/C, mpox virus*, V. cholerae, Salmonella* spp.*, Shigella* spp*., C. difficile,* SARS-CoV-2, influenza A/B viruses, RSV and the VHF panel; the CI is two-sided, so the 21.8% upper bound equals the one-sided 97.5% bound. The “Any enteric virus” and “Any Enterobacterales” rows are composites of the rows above them and are not independent targets. CFU/100 mL ranges are per isolate. All 15 samples were cultured; the protected spring yielded no growth.

### Selection of sampling points

Sampling points were selected purposively based on prespecified public health risk criteria, including visible flooding or flood damage, observed contamination (turbidity, fecal matter, animal access), community or school dependence on the water source, proximity to schools or dense settlement, and failure of water or sanitation infrastructure. Fifteen samples were collected from five locations across five water-source types: reservoirs (n = 3), a protected spring (n = 1), public tap stands (n = 3), floodwater pools (n = 5), and stagnant surface water used for domestic purposes (n = 3) (Table 1).

### Selection of the diagnostic pathogen panel

The diagnostic panel covered the waterborne hazards most relevant after flooding and was aligned with the Ministry of Health’s routine WES portfolio [7]. It included: (i) enteric viruses that are markers of human fecal contamination and common causes of diarrhea (enteric adenovirus, enterovirus, rotavirus A–C) [17]. (ii) bacterial enteric pathogens with outbreak potential in Uganda (Vibrio cholerae, Salmonella spp., Shigella spp., Clostridioides difficile); and (iii) epidemic-prone pathogens under national surveillance at the time of the investigation (SARS-CoV-2, influenza A and B viruses, respiratory syncytial virus (RSV), mpox virus and the viral hemorrhagic fever (VHF) viruses Ebola, Marburg, Rift Valley fever and Crimean–Congo hemorrhagic fever) as stated in Uganda’s National Technical Guidelines for Integrated Disease Surveillance and Response (IDSR) [18].

### Sample collection

Field staff wore personal protective equipment throughout sampling: coveralls, N95 respirators, face shields, double nitrile gloves, and gumboots. At each sampling point, field staff collected a single 500 mL grab sample in a sterile polypropylene bottle. For tap-stand samples, staff collected samples after flaming or disinfecting the outlet and running the tap for 60 seconds. Staff collected reservoir, floodwater, and stagnant-water samples 10–30 cm below the surface, away from the edge. Staff double-bagged containers, surface-disinfected them with 70% ethanol, and transported them on wet ice in insulated cool boxes held at 2–8 °C to CERSL in Kampala, approximately 480 km by road from the sampling area, a journey of about 9–10 h. Every sample reached CERSL within approximately 24 h of collection, and samples were processed on receipt.

### Concentration and nucleic acid extraction

Viral and bacterial nucleic acids were concentrated using magnetic hydrogel particles, in a workflow adapted from a published Nanotrap® protocol validated for SARS-CoV-2 in wastewater [19], with optimized modifications. For each sample, we mixed 35 mL with 100 µL Nanotrap Enhancement Reagent 2 and 525 µL Nanotrap Microbiome A Particles (Ceres Nanosciences), incubated for 10 min at room temperature, and then pelleted on a DynaMag™-15 magnet. Captured material was eluted in 1 mL of elution buffer. We increased the input to 35 mL of surface water because enteric viruses are substantially more dilute in flood-affected surface water than in wastewater and a larger input raises the mass of target presented to the particles. Since the manufacturer’s instructions for use state no maximum sample volume, we scaled the particle volume in the same proportion as the sample (150 µL per 10 mL × 3.5 = 525 µL), preserving the particle-to-sample ratio in the published workflow.

Nucleic acids were extracted from 100 µL of eluate with the QIAamp Viral RNA Mini Kit (RNA targets) and the QIAamp DNA Mini Kit (DNA targets) (Qiagen, Hilden, Germany) and eluted in 100 µL. Each extraction batch included a negative extraction control. We tested extracts on the day of extraction. Because we extracted 100 µL of the 1 mL eluate, each 100 µL extract represents approximately 3.5 mL of the original water sample, and the 5 µL of extract used as a template in each 25 µL reaction (10 µL for the mpox assay) therefore represents approximately 0.18 mL of the original water (0.35 mL for the mpox assay).

### Real-time PCR (qPCR and RT-qPCR)

We tested nucleic acid extracts with commercial real-time PCR kits (Jiangsu BioPerfectus Technologies, Taizhou, China) on a CFX96 Dx system (Bio-Rad, Hercules, CA, USA), following the manufacturer’s instructions for reaction setup, cycling, and interpretation. The panel comprised both qPCR and reverse-transcription qPCR (RT-qPCR) assays; the difference was the targeted pathogen genome type. Targets with a DNA genome — enteric adenovirus, mpox virus, *Vibrio cholerae*, *Salmonella* spp., *Shigella* spp. and *Clostridioides difficile* — were amplified directly by qPCR. Targets with an RNA genome — enterovirus, rotavirus A to C, SARS-CoV-2, influenza A and B viruses, RSV and the Ebola, Marburg, Rift Valley fever and Crimean–Congo hemorrhagic fever viruses — were amplified by one-step RT-qPCR, in which the kit’s reverse-transcription step precedes amplification in the same closed tube. Each reaction contained 20 µL of kit master mix and 5 µL of extract in a final volume of 25 µL; the mpox kit uses 15 µL of master mix and 10 µL of extract in the same final volume. Cycling conditions were those specified in each kit’s instructions for use and are reported per assay in the S1 Table, together with the targets, gene regions, internal controls, positivity cut-offs, manufacturer-stated limits of detection and manufacturer-validated specimen types; entries for the mpox kit are taken from the World Health Organization Emergency Use Listing public report for that assay [20]. Because primer and probe sequences for these commercial kits are proprietary, they are not reported; instead, kit names and catalog numbers are provided [21].

### Quality control

Each run included a field blank, no-template control, a negative extraction control, and the kit-supplied positive and negative controls. All run controls met the acceptance criteria throughout the study. A specimen was classified as positive for a target when it produced a characteristic amplification curve with a Cq at or below the manufacturer’s target-specific cut-off. Positive results were based on a single test run.

Eleven assays included only an endogenous human internal control. Most targeted RNase P, while the *Clostridioides difficile* assay targeted GAPDH (S1 Table). Because the amount of human material in environmental water varies, absence of the endogenous signal could reflect low human input, extraction failure, or amplification inhibition. Detection confirmed amplification of the human target but did not establish adequate recovery of the pathogen target. Negative pathogen results in these assays therefore lacked independent specimen-level confirmation of extraction and amplification adequacy.

The *Salmonella*/*Shigella* assay was the only assay with a kit-supplied exogenous internal control. This control was added to each specimen, control, and blank before extraction. All 15 specimens met the manufacturer’s validity criterion of an internal-control Cq ≤30.0. This control monitored extraction and amplification of the spiked material. Recovery during the preceding concentration step was not assessed.

Molecular methods were performed according to the Environmental Microbiology Minimum Information (EMMI) guidelines [21]. During the emergency deployment, no whole-process recovery control was done, and no matrix-specific limit of detection was established. No standard curves were generated. Cq values were therefore reported as semi-quantitative indicators of target abundance within each assay, and no comparisons were made across assays [21,22].

### Bacteriological culture, colony count enumeration and identification

We cultured raw, undiluted water from every sampling point on the day of receipt. For each sample, we vacuum-filtered three separate 100 mL volumes of undiluted water through sterile 0.45 µm membrane filters and placed one membrane onto each of MacConkey agar with crystal violet, Xylose Lysine Deoxycholate agar, and thiosulfate citrate bile sucrose agar, incubating the plates aerobically at 35–37 °C for up to 18 h. We prepared pure cultures from mixed bacterial growth and identified them by visibly distinct colony morphology. For potable water sources, we considered *E. coli* detection an indicator of fecal contamination. We enumerated pure, distinct colonies and expressed the counts as CFU/100 mL [6,23]. We Gram-stained pure colonies and identified them using MALDI-TOF mass spectrometry (BD™ Bruker MALDI Biotyper® CA System). We calibrated the instrument against the bacterial test standard and accepted identifications with a score of 2.00 or above for species level and 1.70 to 1.99 for genus level. Culture quality control used *Escherichia coli* ATCC 25922 and *Pseudomonas aeruginosa* ATCC 27853. MALDI-TOF does not reliably distinguish *Klebsiella variicola* from *K. pneumoniae*, so species assignments within that complex are presumptive.

### Data management and statistical analysis

We entered field and laboratory results into Microsoft Excel and restructured them into three linked tables: samples (location, water-source type, and culture status), PCR results (one row per sample target, with Cq), and culture isolates (one row per isolate, with species and CFU/100 mL). Targets were counted as reported results rather than individual gene targets, with rotavirus B/C, influenza A and B, and the four VHF viruses each reported as a single result, for a total of 13 reported targets. For each target, detection frequency was calculated as positive samples over samples tested, with exact Clopper–Pearson 95% CIs [24]. For targets with no detections, the upper confidence bound is reported. Bacterial counts were log10-transformed for display. Medians and interquartile ranges were calculated with linear interpolation between order statistics (the NumPy and pandas default). Because sampling was purposive and the sample size was small, comparisons between water-source types are exploratory. Two pre-specified contrasts in the proportion of samples with ≥ 1 enteric virus were tested with two-sided Fisher’s exact tests: floodwater pools versus all other sources, and open water (floodwater pools, stagnant surface water, reservoirs) versus protected or piped sources (tap stands, protected spring). Total bacterial count per sample, summed across the isolates recovered from that sample, was compared between surface water (floodwater and stagnant) and supply water (reservoirs and tap stands) with the Mann–Whitney U test; the sample, not the isolate, was the unit of analysis, and the isolate-level comparison is reported alongside it. No adjustment for multiple comparisons was applied. Analyses used Python 3.13 with pandas 3.0, SciPy 1.18 [25], and statsmodels 0.15, and figures were produced with matplotlib 3.11 [26].

### Ethical considerations

This investigation was part of the Ministry of Health’s public health emergency response to the Kisoro floods and was carried out by authorized personnel under the NHLDS/MoH emergency-response mandate. No human participants or personal identifiers were involved. We obtained permission to sample from district authorities, school administrations, and water-source caretakers. We obtained consent to use photographs of community members for this manuscript. We obscured faces with opaque blocks before publication; no individual is identifiable in the published images, and no other alterations were made.

## Results

### Samples and field conditions

Between 29 March and 1 April 2026, we collected 15 water samples from five flood-affected locations: three reservoirs, one protected spring, three tap stands, five floodwater pools, and three stagnant surface-water points (Table 1). All 15 samples were tested by real-time PCR/RT-PCR and cultured.

Every location had at least one plausible route for fecal contamination of water used by people; these routes are considered alongside the laboratory findings below. Field conditions at each location are shown in Fig 2.

**Fig 2.**
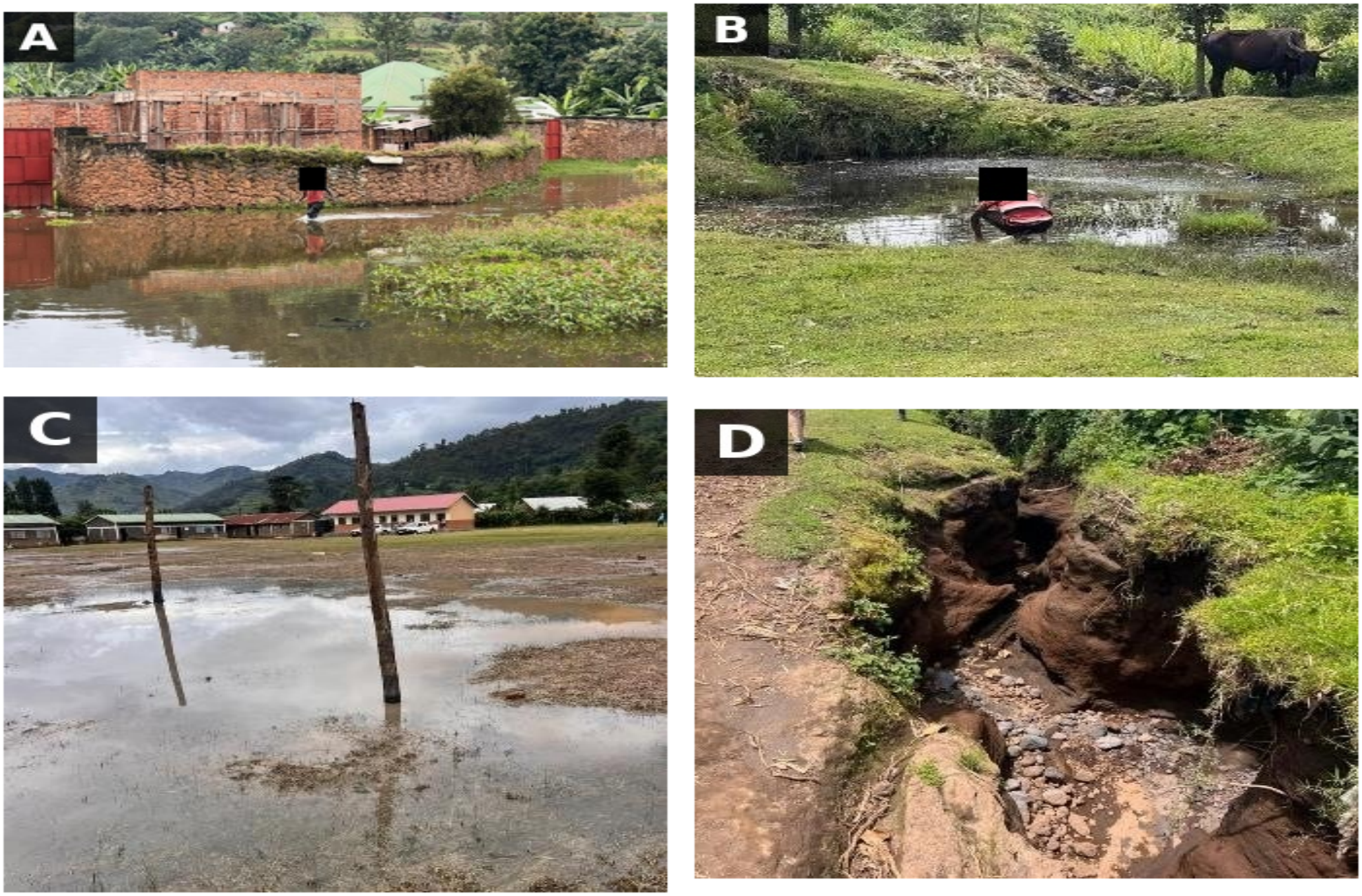
Field conditions at the sampling locations. (A) Floodwater beside homes at Chibumba Trading Center. (B) A community member collecting water from stagnant surface water at Maziba Water Source, with livestock grazing on the bank. (C) Flooded compound at Chibumba Primary School. (D) Gully erosion next to Uganda Martyrs Sooko Secondary School. Panel letters are printed in the upper left corner of each photograph.

### Overview of microbial detections

Fourteen of the 15 samples (93.3%; 95% CI 68.1–99.8) had at least one microbial detection. The only sample with no detection was the protected spring, which was PCR-negative and yielded no growth on culture. Fig 3 shows sample-level results, with underlying values in S2 Table; Table 3 shows detection frequencies with 95% CIs.

**Fig 3.**
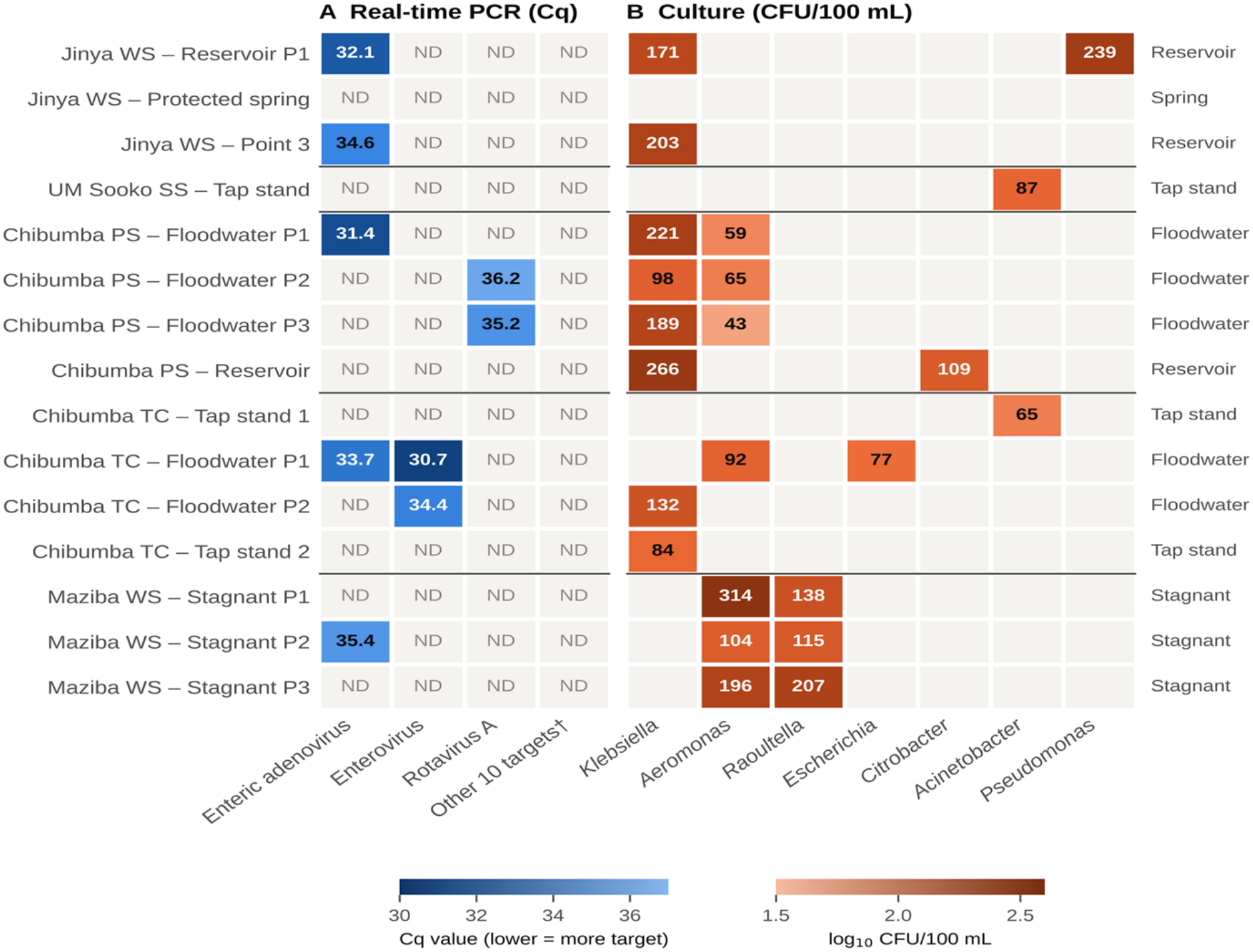
Microbial detections by sample, Kisoro District, 29 March–1 April 2026. (A) Real-time PCR/RT-PCR quantification cycle (Cq) values for the three enteric viruses detected. Darker shading indicates a lower Cq (more target). The ten other targets (rotavirus B/C, mpox virus, V. cholerae, Salmonella spp., Shigella spp., C. difficile, SARS-CoV-2, influenza A/B viruses, RSV and the viral hemorrhagic fever panel) were not detected (ND) in any sample. (B) Bacterial genera recovered by culture, with counts in CFU/100 mL (shading on a log10 scale). The protected spring was cultured and yielded no growth. Rows are grouped by sampling location (horizontal rules), with water-source type shown on the right.

**Fig 4.**
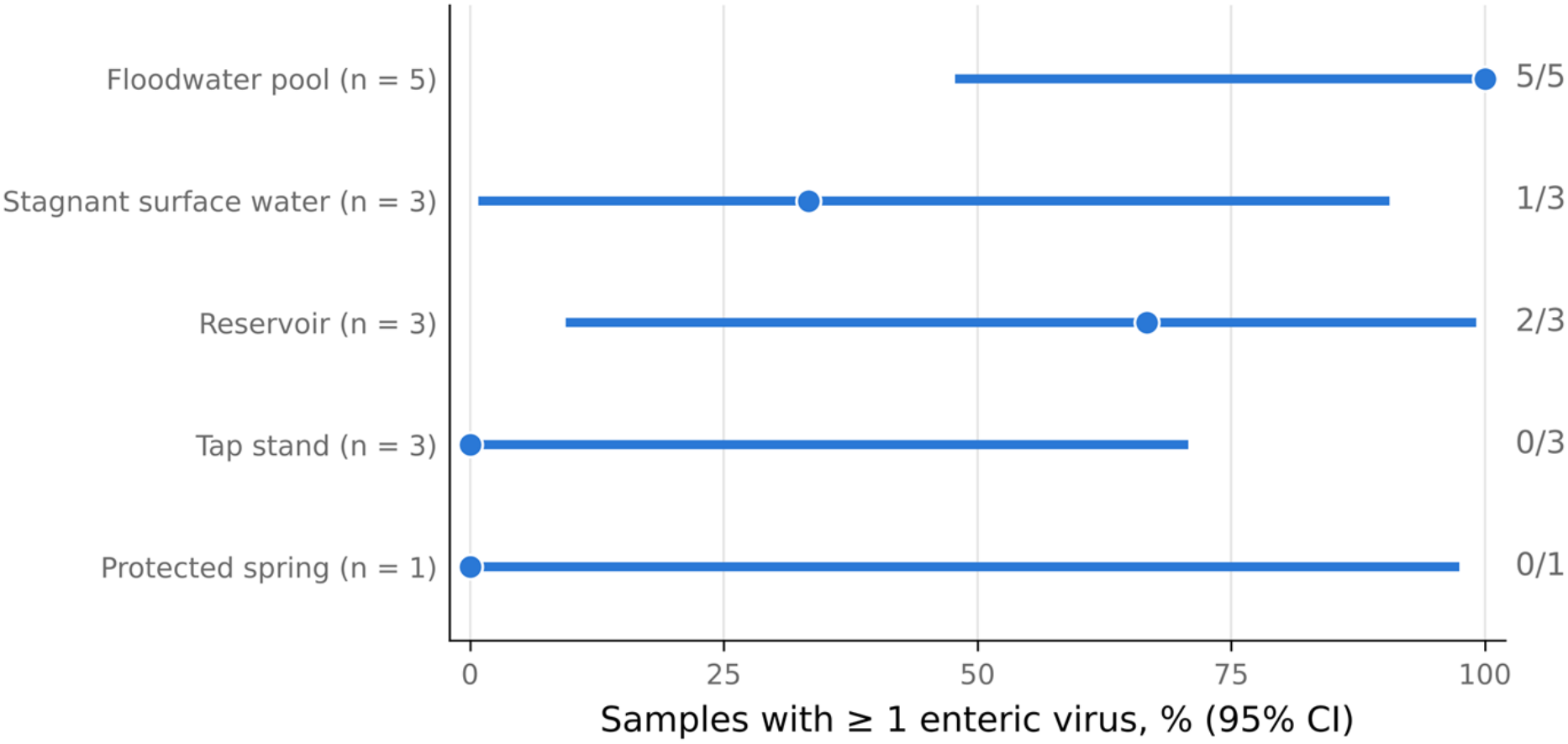
Proportion of samples with at least one enteric virus, by water-source type. Exact (Clopper–Pearson) 95% confidence intervals are shown; the fraction beside each interval is positive samples over samples tested. The protected spring was PCR-tested and cultured, and yielded neither. Detections by organism group are shown in S1 Fig.

### Enteric viruses

At least one enteric virus was detected in 8 of 15 samples (53.3%; 95% CI 26.6–78.7), for a total of nine detections. Enteric adenovirus was the most frequent (5/15, 33.3%; 95% CI 11.8–61.6) and was found at four of the five locations: Jinya Reservoir P1 and Point 3, Chibumba Primary School Floodwater P1, Chibumba Trading Center Floodwater P1, and Maziba Stagnant P2. Enterovirus was detected in both floodwater pools at Chibumba Trading Center (2/15, 13.3%; 95% CI 1.7– 40.5). Rotavirus A was detected in two of the three floodwater pools in the Chibumba Primary School compound (2/15, 13.3%; 95% CI 1.7–40.5). One sample, Chibumba Trading Center Floodwater P1, contained two viruses (enteric adenovirus and enterovirus) and E. coli.

Detection varied by water-source type (**Error! Reference source not found.**; detections by organism group are shown in S1 Fig). Every floodwater pool contained at least one enteric virus (5/5; 95% CI 47.8–100), compared with 2 of 3 reservoirs, 1 of 3 stagnant surface-water points, and none of the three tap stands or the protected spring. In exploratory analysis, enteric-virus positivity was higher in floodwater pools than in all other sources combined (5/5 vs. 3/10; Fisher’s exact p = 0.026) and higher in open water than in tap stands and the protected spring combined (8/11 vs. 0/4; p = 0.026).

All viral signals were late. Cq values ranged from 30.72 to 36.21 (median 34.35; interquartile range 32.12–35.23), and 3 of 9 detections had a Cq ≥ 35: both rotavirus A detections (35.23 and 36.21) and the adenovirus detection at Maziba (35.43) (S2 Fig). Enteric adenovirus Cq values ranged from 31.45 to 35.43 (median 33.73).

Rotavirus B/C, mpox virus, V. cholerae (O1, O139 and non-O1/non-O139), Salmonella spp., Shigella spp., C. difficile, SARS-CoV-2, influenza A and B viruses, RSV and the four VHF viruses were not detected in any of the 15 samples (0/15; upper 95% confidence bound 21.8%).

### Bacterial contamination

Culture yielded growth from 14 of the 15 samples; the protected spring yielded none. In total, we recovered 23 isolates belonging to 10 species and 7 genera (S2 Table). Counts ranged from 43 to 314 CFU/100 mL (median 115; interquartile range 86–200) (S2 Fig).

*Klebsiella* spp. were the most frequent isolates (8/15 samples, 53.3%; 95% CI 26.6–78.7): *K. oxytoca* in five samples and *K. variicola* in three. *Klebsiella* was recovered from all three reservoirs, four of five floodwater pools and one tap stand, at 84 to 266 CFU/100 mL. *Aeromonas* spp. (*A. hydrophila* in five samples, *A. veronii* in two) were isolated from 7/15 samples (46.7%; 95% CI 21.3–73.4) and were confined to floodwater pools and stagnant surface water. The highest count was *A. hydrophila* at Maziba Stagnant P1 (314 CFU/100 mL). *Raoultella ornithinolytica* was recovered from all three Maziba samples (115-207 CFU/100 mL). Overall, Enterobacterales were present in 12 of the 15 cultured samples (80.0%; 95% CI 51.9–95.7).

*E. coli*, the only fecal-specific bacterial indicator in the panel, was isolated from one sample, Chibumba Trading Center Floodwater P1 (77 CFU/100 mL); this was the same pool that contained enteric adenovirus and enterovirus. *Citrobacter freundii* (Chibumba Primary School reservoir) and *Pseudomonas putida* (Jinya Reservoir P1) were each isolated once.

All three tap stands yielded bacteria: *Acinetobacter nosocomialis* (Uganda Martyrs Sooko SS, 87 CFU/100 mL), *A. calcoaceticus* (Chibumba Trading Center Tap stand 1, 65 CFU/100 mL) and *K. oxytoca* (Chibumba Trading Center Tap stand 2, 84 CFU/100 mL). Total bacterial count per sample did not differ between surface water (floodwater and stagnant; median 226 CFU/100 mL, 8 samples) and supply sources (reservoirs and tap stands; median 145 CFU/100 mL, 6 samples; Mann–Whitney p = 0.35). The same comparison at the isolate level, treating the two isolates recovered from nine samples as independent, also showed no difference (median 115 versus 140 CFU/100 mL; p = 0.65).

### Combining laboratory and field findings identified three settings of particular concern

Chibumba Primary School: All three floodwater pools in the school compound contained an enteric virus: rotavirus A in two and enteric adenovirus in one. All three also yielded K. oxytoca and Aeromonas spp. These findings coincided with a flooded compound, poor drainage, and no functional hand-washing facilities, so children were in direct contact with water containing human enteric virus signals. The school reservoir was PCR-negative but grew K. oxytoca (266 CFU/100 mL, the highest Klebsiella count) and C. freundii. A news report of a visit to the school published on 23 March 2026 described the compound as submerged, with school toilets still under water and more than 800 pupils struggling to access basic sanitation, and quoted the head teacher warning of a possible outbreak of waterborne diseases [15].

Chibumba Trading Center: Both floodwater pools next to submerged homes and latrines contained enterovirus, and one also contained enteric adenovirus and *E. coli.* This was the only sample with combined viral and bacterial evidence of fecal contamination. Neither tap stand at the trading center contained an enteric virus, but both yielded bacteria, including *K. oxytoca* at Tap stand 2.

Jinya and Maziba water sources: At Jinya, enteric adenovirus was detected in both reservoir samples (Cq 32.12 and 34.56). This reservoir water was being used without treatment; its diversion channel was flooded, and animals had access to it. The protected spring at the same location was PCR-negative. At Maziba, all three stagnant-water samples yielded *A. hydrophila* or *A. veronii* together with *R. ornithinolytica*, and one contained enteric adenovirus near the detection limit (Cq 35.43). Households were collecting this water while livestock had unrestricted access.

## Discussion

Environmental surveillance was deployed in a rural, non-sewered district within days of a flood, using existing national laboratory capacity, and it returned usable information about the water people were drinking and washing with. Fifteen samples were collected, transported 480 km, and tested within four days of field deployment. Human enteric virus signals were detected in just over half of the samples; every floodwater pool contained at least one enteric virus, and viable Gram-negative bacteria were recovered from 14 of the 15 cultured samples, including all three tap stands.

The finding with the clearest operational meaning is that enteric virus signals were not confined to transient floodwater. Enteric adenovirus was detected in both reservoir samples at Jinya, a source from which residents drew untreated water, and in stagnant surface water at Maziba, where households collected water while livestock had unrestricted access. Enteric adenovirus is a human-specific fecal marker that is relatively stable in water and is widely used as an indicator of viral water quality [17], so these detections point to human fecal input at domestic-use sources rather than flood debris alone. The co-location of these results with flooded diversion channels, unsecured inspection chambers and animal access offers a plausible contamination pathway and identifies specific structures to repair. The contrast between source types is consistent with that reading: all five floodwater pools were positive for at least one enteric virus, while the three tap stands and the protected spring were negative. Those comparisons are exploratory, the sample was purposive, and the confidence intervals are wide, so the pattern describes these 15 samples rather than the district.

The detection frequencies reported here are high for surface water but not implausible for water sampled days after a flood. Monitoring of Lake Victoria shoreline water at Homa Bay, Kenya, found human adenovirus in 11 of 216 samples (5.1%), with detection linked to proximity to pit latrines and sewage works [27]. Surveys of surface water used for irrigation in the Mansoura and Giza regions of Egypt found at least one enteric virus in 41.6% of samples [28], closer to the 53.3% found here. The gap between a 5% background prevalence in an open lake and the frequencies in this investigation is what a flood would be expected to produce in a catchment served by on-site sanitation: latrine contents and surface runoff mobilized into standing water over a few days. The same pattern of contamination reaching water people treat as safe was described after the 2011 Thailand floods, where most tap water samples and all filtered tap water samples were contaminated with Vibrio cholerae, and Shigella sp. was detected in tap water but not in any floodwater samples [29]. In this study, tap stands were likewise negative for enteric viruses, yet all three grew Gram-negative bacteria. Floodwater and the supply system can carry different hazards, and a protocol that sampled only the visible floodwater would have missed the second.

All nine viral detections had Cq values between 30.72 and 36.21, and three were at or above Cq 35. Without standard curves, these values are semi-quantitative, are not comparable across assays, and indicate low target concentrations near the limit of detection [21,22]. Detection of nucleic acid does not demonstrate infectious virus. The data support the conclusion that human enteric virus genetic material was present at low levels in these waters, not that high viral loads or quantified infection risks were measured.

E. coli, the WHO fecal indicator for drinking water [6], was isolated from one sample only, at 77 CFU/100 mL in the Chibumba Trading Center floodwater pool; no supply source yielded it. Because organisms were enumerated by membrane filtration of 100 mL, the counts are expressed in the units in which drinking-water guideline values are set, but the protocol used MacConkey agar rather than the chromogenic coliform agar specified in ISO 9308-1 [23], so recovery of stressed or injured organisms may have been incomplete, and absence of *E. coli* elsewhere cannot be read as absence of fecal contamination. The remaining isolates — *Klebsiella*, *Raoultella*, *Citrobacter*, *Aeromonas*, *Acinetobacter* and *Pseudomonas* — belong to the broader coliform and environmental group and are not fecal-specific. They are better read as evidence of poor microbial water quality and of opportunistic organisms in water for domestic use. On that reading, the enteric viruses, which are human-specific, carry most of the evidence for fecal contamination in this dataset, and the culture results chiefly show that water from tap stands and reservoirs was not microbiologically safe.

Non-detections are informative only within narrow limits. Although the national seasonal outlook for March to May 2026 warned of increased risk of cholera, typhoid, and dysentery in districts including Kisoro [11] V. cholerae, Salmonella spp., and Shigella spp. were not detected in any sample. Two interpretations are possible, and this study cannot distinguish between them: either these organisms were absent from the sampled water at detectable concentrations, or the assays failed to detect them at the concentrations present. Therefore, these findings were not taken as reassurance that epidemic-prone enteric bacteria were absent from the district’s water.

### One Health and multisectoral working

The investigation was carried out jointly by the National Health Laboratory and Diagnostic Services, the Central Emergency Response and Surveillance Laboratory and the Department of Environmental Health, consistent with the operational One Health approach described for Uganda [16]. Deploying environmental health officers alongside laboratory scientists changed what the laboratory results could support: a positive adenovirus result in a reservoir becomes actionable when the same visit documents a flooded diversion channel, unsecured inspection chambers, animal access and direct abstraction of untreated water. Without that record, it identifies a hazard but not a point of intervention.

### Complementing clinical surveillance

Clinical surveillance detects waterborne disease after people fall ill and seek care, and both steps are slower when a disaster disrupts services [7]. Environmental sampling measures the exposure itself and so acts earlier in the causal chain. In a flood-pulse river system in northern Botswana, river height and *E. coli* concentration were associated with weekly under-five diarrheal presentations, with rainfall and water-quality shifts preceding case counts [30], evidence that in surface-water-dependent African populations the environmental signal can move ahead of the clinical one. Wastewater surveillance has repeatedly tracked or preceded clinical signals for enteric and respiratory pathogens [9], and sentinel environmental surveillance has informed decision-making in African settings with limited sewerage [10]. We collected no clinical surveillance data for Kisoro, and the assessment form fields intended to record the immediate risk rating, the actions recommended and taken, and any referral to the district team were left blank, so no contemporaneous record exists of which interventions were followed. We therefore cannot claim that this investigation detected contamination before an outbreak or caused any specific response. Pairing future deployments with HMIS/DHIS2 diarrheal-disease trends and a record of actions taken would make that contribution measurable.

### Strengths and limitations

The strengths of this investigation were its speed, its coverage of the water sources people were actually using rather than wastewater alone, the combination of molecular and culture-based methods, and the structured field assessment recorded alongside each sample.

The limitations fall into three groups. The first concerns what the sample can represent. Sampling was purposive, confined to high-risk locations, and limited to 15 samples from five locations collected on a single occasion, so the results describe neither the district nor any change over time; no epidemiological follow-up was undertaken, so no association with subsequent illness can be assessed.

The second group, and the most important for interpretation, concerns what a negative result means. We did not process recovery controls, so we cannot distinguish a negative result from a failed concentration or extraction. We adapted the concentration workflow from a protocol validated for SARS-CoV-2 in wastewater at a smaller input volume [19], rather than for enteric viruses in surface water. The endogenous internal control in most assays targets a human gene whose signal in environmental water reflects fecal load rather than extraction quality, so we could not formally assess inhibition. Every commercial kit is validated by its manufacturer for clinical specimens, and none for environmental water, so sensitivity and specificity in concentrated water are unknown, and the manufacturers’ limits of detection in S1 Table should not be assumed to apply here; the enterovirus kit in particular is validated only for throat swabs and carries a Cq cut-off of 35.5 against 40 for most other assays, so a weak enterovirus signal in water could fall below the positivity threshold. Taken together, these constraints mean the detections reported here are more likely to understate than to overstate the extent of contamination.

The third group concerns quantification. No standard curves were run, so Cq values are semi-quantitative only, and PCR detection establishes neither viability nor infectivity. On the culture side, the protocol departed from ISO 9308-1 in both the culture medium and the incubation time, so the counts are not standard ISO results; each count rests on a single filtration per sample and therefore carries Poisson uncertainty of roughly ±30% at the lowest counts recorded; nine samples yielded two isolates each, so isolate-level counts are clustered within samples and the comparison between source groups was made on the per-sample total; and samples reached the laboratory about 24 h after collection, at the upper limit of the interval recommended for microbiological water samples, so the counts may understate the densities present at the time of sampling.

### Implications for practice

Two practical points follow. First, post-flood assessment should include the water sources communities rely on, not only visible floodwater: in this investigation, reservoirs and tap stands used for domestic purposes yielded both viral and bacterial detections. Second, results are valuable only when linked to action; recording which water points were chlorinated, closed, or repaired, and when, would let future investigations report what surveillance achieved and what it found. These steps align with WHO guidance on prioritizing and integrating WES [7] and with the emergency-response and disaster-risk-reduction frameworks that guide such investigations [31,32].

## Conclusion

Rapid WES after the March 2026 Kisoro floods was operationally feasible using national laboratory capacity. It identified low-level human enteric virus signals and viable Gram-negative bacteria in flood-affected water, including water from sources used for domestic purposes at a school, a trading center, and two community water points. Enteric adenovirus was detected in untreated reservoir water, and every floodwater pool sampled contained at least one enteric virus, whereas tap stands and the protected spring were PCR-negative. Combined with field observations of submerged latrines, damaged water infrastructure, and livestock access, these findings provide evidence to inform targeted WASH action, risk communication, and intensified clinical surveillance after floods. Incorporating environmental surveillance into flood preparedness, with process controls, standard fecal-indicator enumeration, and a prospective link to clinical surveillance data, would strengthen its contribution to early warning for climate-sensitive waterborne disease in Uganda and comparable settings.

## Recommendations

The Ministry of Health should consider environmental surveillance a standard component of the public health response to floods and other climate-related disasters, with a defined sampling protocol, quality controls and a reporting route to district WASH and surveillance teams. Within affected communities, priority actions arising from this investigation include protecting reservoirs from runoff and animal access, repairing flooded diversion channels and inspection chambers, restoring safe water and hand-washing facilities in affected schools, promoting household water treatment, and intensifying surveillance for diarrheal disease in the affected sub-counties.

## Data Availability

All data generated or analyzed from this study are included in this manuscript.

## Abbreviations

CCHF: Crimean–Congo hemorrhagic fever
CERSL: Central Emergency Response and Surveillance Laboratory
CFU/100 mL: colony-forming units per 100 milliliters
CI: confidence interval
COVID-19: coronavirus disease 2019
Cq: quantification cycle
EH-RNA: Environmental Health Rapid Needs Assessment
EMMI: Environmental Microbiology Minimum Information
IDSR: Integrated Disease Surveillance and Response
HMIS/DHIS2: Health Management Information System / District Health Information Software2
IFU: instructions for use
LoD: limit of detection
MIQE: Minimum Information for Publication of Quantitative Real-Time PCR Experiments
MoH: Ministry of Health
NHLDS: National Health Laboratory and Diagnostic Services
PCR: polymerase chain reaction
RSV: respiratory syncytial virus
RT-PCR: reverse transcription polymerase chain reaction
RVF: Rift Valley fever
SARS-CoV-2: severe acute respiratory syndrome coronavirus 2
VHF: viral hemorrhagic fever
WASH: water, sanitation and hygiene
WES: wastewater and environmental surveillance
WHO: World Health Organization

## Competing interests

The authors have declared that no competing interests exist.

## Funding

The Ministry of Health, Uganda, conducted and funded this investigation through the Department of National Health Laboratory and Diagnostic Services as part of its statutory public health emergency response. As the implementing body, the Ministry participated in study design, data collection and the decision to publish. No external grant funding was received.

## Author contributions

Conceptualization: AN, SN

Methodology: AN, CT

Investigation: IM, VN, CT

Data curation: CT, JK, IM

Validation: AN, JK, IM

Formal analysis: AN, JK, IM, CT

Supervision: VN, GN

Resources: AN, SN

Writing – original draft: AN, CT

Writing – review & editing: AN, CT, VN, JK, IM, VU, JE, GN, HN, SN.

All authors reviewed and approved the final manuscript.

## Acknowledgments

We sincerely thank all the staff and management of the Central Emergency Response and Surveillance Laboratory for their support throughout the study, the Kisoro District Health Team, and the communities and schools that allowed sampling.

## Supporting information

S1 Appendix. Observation fields recorded in the post-flood environmental health assessment.

S1 Table. Real-time PCR and RT-PCR assays used, with cycling conditions. Kit names and catalog numbers; targets reported; nucleic acid type; gene targets; internal controls; cycling conditions on the CFX96 Dx; positivity cut-offs; manufacturer-stated limits of detection; and manufacturer-validated specimen types for all twelve kits.

S2 Table. Results by sample: enteric-virus real-time PCR/RT-PCR (Cq) and bacterial culture (species, CFU/100 mL). Sample-level results for all 15 samples, showing the quantification cycle for each enteric virus detected and the bacterial species recovered, with counts in CFU/100 mL.

S1 Fig. Microbial detections by water-source type and organism group. Each enteric-virus PCR detection and each bacterial isolate count as one detection; the three enteric viruses are stacked below the three bacterial groups; segment counts are printed inside each segment and the column total above each bar. Enterobacterales comprise *Klebsiella*, *Raoultella*, *Citrobacter* and *E. coli*; non-fermenters comprise *Pseudomonas* and *Acinetobacter*.

S2 Fig. Distribution of quantitative results. (A) Cq values of the nine enteric-virus detections. The axis is inverted so that higher target abundance plots higher; the shaded band marks Cq ≥ 35. Cq values are comparable only within an assay. (B) Counts (CFU/100 mL, log scale) of the 23 bacterial isolates by genus. Marker shape and color indicate water-source type.

## Notes

### Competing Interest Statement

The authors have declared no competing interest.

